# Middle Meningeal Artery Collaterals in Moyamoya Disease: Posterior Cerebral Artery Involvement and Cortical Infarction

**DOI:** 10.64898/2026.12.08.26370012

**Authors:** Liming Zhao, Hao Liang, Alexandra Morozova, Zhenwei Li, Shangyu Jin, Ke Yang, Ke Li, Charles Gariepy, Yang Liu, Tao Gao, Yuxue Sun, Gaochao Guo, Ziqiang Liu, Ivan Radovanovic, Hugo Andrade-Barazarte, Chaoyue Li

**Affiliations:** Department of Neurosurgery, Henan Provincial People’s Hospital; Zhengzhou University People’s Hospital, Zhengzhou, China; Department of Neurosurgery, Toronto Western Hospital, University Health Network, Toronto, Canada; Krembil Brain Institute, University Health Network, Toronto, Canada

**Keywords:** moyamoya disease, middle meningeal artery, collateral circulation, posterior cerebral artery, cerebral infarction, digital subtraction angiography

## Abstract

**Background:** Spontaneous transdural middle meningeal artery (MMA) collaterals provide an extracranial route of cortical supply in moyamoya disease; their architecture, distribution, and relationship to prior infarction remain unclear.

**Methods:** Out of 2,622 patients that underwent angiographic screening, functional external carotid artery (ECA) supply was found in 298 hemispheres (290 MMA-positive, 8 other ECA sources only); 293 ECA-negative hemispheres were randomly selected. Angiography assessed MMA divisions, recipient lobes, supply extent, and dural entries. Models accounted for within-patient correlation. Lobar infarction was assessed using recipient-hemisphere-stratified conditional logistic regression and patient-level bootstrap, accounting for overlapping and cross-midline supply.

**Results:** Among 459 patients (591 hemispheres), 290 were MMA-positive: 208 (71.7%) had anterior-division-only supply, 64 (22.1%) involved both divisions, and 18 (6.2%) had posterior-division-only supply; 115 (39.7%) had multilobar supply and 109 (37.6%) multiple entries. PCA stenosis/occlusion was associated with posterior-division participation (adjusted odds ratio [OR], 3.14 [95% CI, 1.56–6.35]), multilobar supply (OR, 2.96 [95% CI, 1.52–5.77]), and multiple entries (OR, 2.88 [95% CI, 1.47–5.64]). Regional analysis included 229 patients, 267 recipient hemispheres, and 1,068 lobes. Prior cortical infarction occurred in 89/418 covered (21.3%) and 60/650 uncovered lobes (9.2%). Within-hemisphere analysis showed an association (OR, 2.22 [95% CI, 1.13–4.34]; P=0.021), consistent in sensitivity analysis (OR, 2.04 [95% CI, 1.03–4.03]; P=0.040).

**Conclusions:** Spontaneous MMA collaterals contribute to native cortical supply, with their architecture associated with PCA involvement. Their cortical coverage is associated with prior infarction but does not establish adequate perfusion. Preoperative mapping may inform their preservation during revascularization.

## Introduction

Moyamoya disease is a chronic cerebrovascular disorder characterized by progressive stenosis or occlusion of the terminal internal carotid arteries and their major branches, accompanied by abnormal basal vascular networks.[1,2] As intracranial arterial supply becomes restricted, affected tissue may receive alternative blood flow through the basal moyamoya vessels, posterior-circulation leptomeningeal collaterals, and transdural anastomoses arising from the external carotid artery (ECA).[1,3–5] Several routes may supply the same affected region, but their anatomy and cortical coverage vary between patients and between hemispheres. Even hemispheres at similar Suzuki stages may have different collateral networks. The severity of major arterial stenosis or angiographic stage alone therefore cannot fully describe the alternative supply reaching the cortex.

Angiographic studies have assessed several components of collateral circulation in moyamoya disease, including leptomeningeal supply from the posterior cerebral artery (PCA) to anterior-circulation territories.[6] PCA stenosis or occlusion has been associated with clinical presentation and ischemic burden.[7,8] The severity of PCA involvement, however, is distinct from the extent of collateral filling that the PCA provides to the anterior circulation. The middle meningeal artery (MMA) is another source of native transdural cortical supply. Recent work has described involvement of its anterior and posterior divisions, the cortical lobes reached, and associations with angiographic stage and PCA collaterals.[9] Other studies have linked transdural collateralization to disease severity, relative perfusion differences, infarction patterns, and selected surgical features.[10,11] Less is known about the extent and lobar distribution of cortical territories supplied by the MMA, the number and location of dural entry points, and how these features relate to PCA involvement and leptomeningeal collateral filling. Transdural MMA supply differs substantially among hemispheres. Some have a relatively limited anterior-division anastomosis supplying frontal cortex; others have both MMA divisions involved, several distinct dural entries, and supply extending across multiple lobes. These pathways also exist within a broader collateral network. When anterior cerebral artery (ACA) and middle cerebral artery (MCA) supply is compromised, PCA-derived leptomeningeal connections may contribute to anterior-circulation perfusion. PCA stenosis or occlusion may, in turn, alter this contribution. Thus, PCA involvement and PCA-to-anterior leptomeningeal collateral filling represent distinct features that warrant separate consideration when examining MMA architecture. A further question concerns the regional distribution of cortical injury: hemisphere-level analyses may obscure differences in prior infarction between MMA-covered and uncovered lobes within the same hemisphere.

Using preoperative digital subtraction angiography (DSA), we characterized the cortical territories and transdural routes of spontaneous functional MMA collaterals in moyamoya disease. We examined how MMA architecture relates to PCA involvement and PCA-to-anterior leptomeningeal collateral supply and assessed the spatial correspondence between MMA coverage and prior cortical infarction at the lobar level.

## Methods

### Study Design and Population

This single-center retrospective observational study was conducted at Henan Provincial People’s Hospital. Preoperative DSA was used to assess cortical supply from spontaneous MMA collaterals in moyamoya disease. The hospital’s ethics committee approved the study (approval No. sy-2026-62) and waived written informed consent. Moyamoya disease was diagnosed according to the revised 2021 Japanese diagnostic criteria.[2]

The screening registries for 2024 and 2025 contained 2,885 patients with moyamoya disease (1,273 in 2024 and 1,612 in 2025). Of these, 263 had not undergone DSA and could not be assessed for functional transdural collaterals. The remaining 2,622 patients, representing 5,244 potential hemispheres, entered angiographic screening. Registry year was assigned from the screening record; the date of DSA was taken from the actual imaging record.

Eligible hemispheres required preoperative DSA to assess major intracranial arterial disease and functional ECA-derived supply, no prior revascularization, and the clinical and imaging information required for the main analyses. Conventional vascular risk factors, including hypertension and diabetes, were not exclusion criteria on their own. Patients without perfusion imaging remained eligible for the primary angiographic analysis.

Among eligible screened hemispheres, 298 had spontaneous functional ECA supply. Functional MMA supply was present in 290. The other 8 had functional supply from a non-MMA ECA source only: the superficial temporal artery in 2 hemispheres and the occipital artery in 6. MMA-positive hemispheres could also receive supply from other ECA branches; each hemisphere was counted once.

From hemispheres meeting the same basic eligibility criteria but showing no functional ECA supply, 293 comparison hemispheres were selected by the random-number method, yielding an approximate 1:1 numerical ratio to the MMA-positive group. Neither individual matching nor propensity-score matching was performed.

The detailed cohort comprised 459 patients and 591 hemispheres: 132 patients contributed both hemispheres and 327 contributed one (Figure 1). Analyses of MMA architecture were restricted to the 290 hemispheres with functional MMA supply. The 8 hemispheres with non-MMA ECA supply only were described separately and excluded from the principal comparison of MMA-positive and ECA-negative hemispheres. Because ECA-negative hemispheres were sampled, the proportion of MMA-positive hemispheres in the detailed cohort cannot be used to estimate prevalence in the entire screened population.

**Figure 1.**
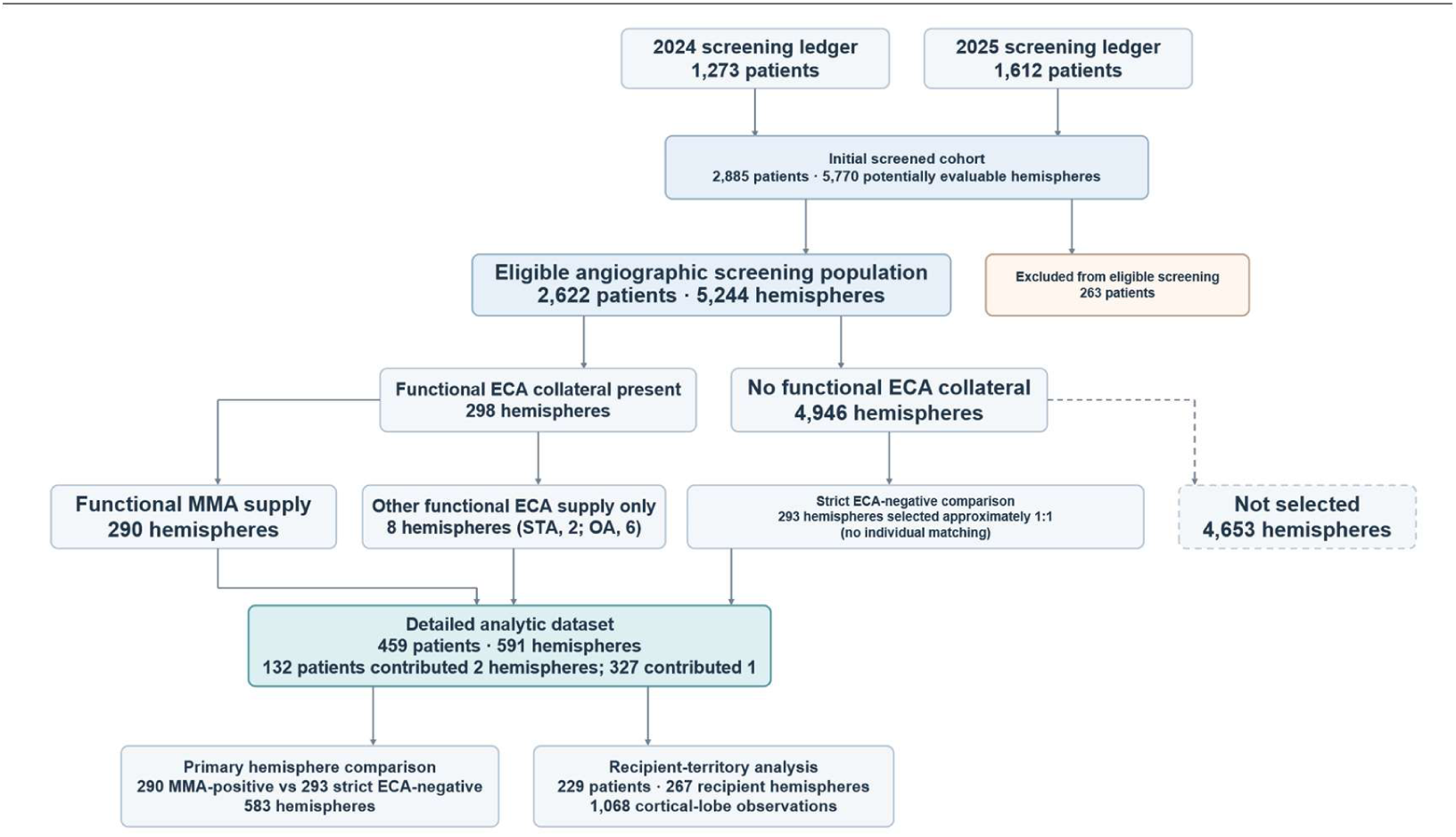
Study population and analytic cohorts. The screening registries for 2024 and 2025 included 2,885 patients. After excluding 263 patients without digital subtraction angiography (DSA), 2,622 patients (5,244 potential hemispheres) underwent angiographic screening. Functional external carotid artery (ECA) collateral supply was identified in 298 hemispheres, including 290 with middle meningeal artery (MMA) supply and 8 with superficial temporal artery (STA)- or occipital artery (OA)-only supply. From hemispheres without functional ECA supply, 293 were randomly selected as the comparison group without individual matching. The detailed analytic cohort comprised 459 patients and 591 hemispheres. The primary comparison included 583 hemispheres (290 MMA-positive and 293 strictly ECA-negative). Regional analyses included 229 patients, 267 actual recipient hemispheres, and 1,068 cortical-lobe observations.

### Definition and Angiographic Assessment of Functional MMA Collaterals

Two neurosurgeons experienced in cerebrovascular imaging independently reviewed the DSA studies and available MRI examinations. Disagreements were resolved by joint review and consensus.

Functional MMA collateral supply was defined as angiographic filling of intracranial cortical arteries through transdural anastomoses arising from an MMA branch, with an identifiable cortical recipient territory on preoperative DSA. MMA enlargement, increased dural vascularity, or focal enhancement without clear cortical arterial filling did not qualify as functional MMA supply.

Branch participation was categorized as anterior division only, posterior division only, or combined anterior and posterior divisions. The frontal, parietal, temporal, and occipital lobes receiving cortical supply were recorded from DSA. A hemisphere could have more than one recipient lobe; supply to two or more lobes was defined as multilobar supply.

The extent and spatial distribution of MMA cortical supply were assessed on preoperative lateral DSA images using a predefined three-grade scale, with the projected cortical territory of the recipient hemisphere as the reference. Grade 1 indicated a single contiguous cortical territory covering less than one-third of the hemisphere; grade 2, a single contiguous territory covering one-third to two-thirds; and grade 3, coverage exceeding two-thirds or the presence of two or more spatially separate cortical recipient territories, regardless of their combined extent. This grading described the angiographically visible extent and distribution of MMA cortical filling rather than quantitative blood flow or the adequacy of tissue perfusion.

An independent transdural entry was defined as a distinct route by which an MMA-derived vessel entered the intracranial compartment and supplied cortical arteries. Branches that converged within the dura before crossing through one entry were counted as one route; spatially separate entries were counted individually.

MMA branch participation, recipient lobes, supply extent, and the number of independent entries were recorded as separate features rather than combined into a composite score. Representative angiographic findings and assessment examples are shown in Supplemental Figure S1.

For MMA supply crossing the midline, both the hemisphere of arterial origin and the actual cortical recipient hemisphere were recorded. Branch and entry characteristics were attributed to the source hemisphere; territorial coverage and its correspondence with brain injury were assessed in the actual recipient hemisphere.

### Intracranial Arteriopathy and Other Collateral Pathways

Suzuki stage (I–VI) was assigned from preoperative DSA,[12] together with the presence of ACA, MCA, and PCA stenosis or occlusion.

PCA arteriopathy was evaluated separately from PCA-to-anterior leptomeningeal collateral supply. PCA arteriopathy was defined by stenosis or occlusion of the PCA. The extent of leptomeningeal filling into ACA- or MCA-related cortical territories was graded from 0 to 3 using the study’s predefined criteria: grade 0 indicated no extension into the anterior circulation, and grades 1–3 indicated progressively greater extension. Representative angiograms for each grade appear in Supplemental Figure S2.

Among MMA-positive hemispheres, we examined associations of PCA involvement with posterior-division participation, multilobar supply, greater supply extent, and multiple independent dural entries, taking into account Suzuki stage, ACA and MCA disease, and the separately graded PCA leptomeningeal collateral supply.

### Assessment of Prior Infarction and Recipient Territories

Prior cerebral infarction was ascertained by combining a documented clinical history, diagnoses in medical records, and reports of previous imaging examinations. Available MRI from our center was used to record lesion location in the frontal, parietal, temporal, and occipital lobes and deep structures.

For some infarctions diagnosed at outside hospitals, images from the original event could not be retrieved. The available MRI examinations at our center consisted mainly of diffusion-weighted imaging (DWI) and apparent diffusion coefficient (ADC) maps, and conventional structural sequences, including FLAIR, were unavailable in some patients. Prior infarction was therefore not determined from the available DWI and ADC sequences alone. Lobar localization also incorporated previous radiology reports and the available images. Lesions that could not be assigned reliably to a specific lobe were excluded from regional correspondence analyses. For these analyses, the unit was the hemisphere actually receiving MMA supply, and the supplied lobes identified on DSA were compared with the distribution of prior cortical infarction on that side.

Cross-midline MMA supply was recorded for 23 source records. Seven could be linked to the corresponding contralateral recipient-hemisphere record and merged. The remaining 16 lacked a verifiable recipient-side record and were excluded from regional injury analyses but retained in analyses of MMA architecture.

When several MMA sources supplied the same cortical lobe, coverage of that lobe was counted only once. After reconciling cross-midline supply and duplicate lobe coverage, the regional dataset comprised 229 patients, 267 actual recipient hemispheres, and 1,068 cortical-lobe observations. Assembly of the recipient-side dataset is documented in Supplemental Table S1.

The principal regional analysis compared the distribution of prior cortical infarction between MMA-covered and uncovered lobes within the same hemisphere. Correspondence was assessed at the lobar level; no precise registration between DSA supply boundaries and MRI lesion boundaries was performed. In the absence of longitudinal angiography, the temporal order of infarction and MMA collateral development could not be established.

### Perfusion Assessment

Preoperative cerebral blood flow (CBF) and cerebral blood volume (CBV) measurements were available for a subset of patients. Because equipment and postprocessing differed across examinations, unstandardized absolute perfusion values were not compared across platforms. Instead, for each examination, the ratio of a study-side region of interest (ROI) to its contralateral homologous ROI was calculated and natural-log transformed. The contralateral ROI served only as a within-examination reference and was not assumed to have normal perfusion.

Perfusion analysis was exploratory and restricted to MMA-positive hemispheres without prior hemispheric infarction or cross-midline MMA supply and with valid paired bilateral data. Relative CBF and CBV were compared between covered and uncovered frontal, parietal, and temporal lobes according to the observed MMA supply. Because the scans were acquired after the collaterals had formed, they characterized resting perfusion at the examination time only. They could not reconstruct perfusion before collateral development, and resting CBF or CBV was not treated as a surrogate for cerebrovascular reserve.

### Statistical Analysis

Continuous variables are summarized as medians and interquartile ranges; categorical variables, as counts and percentages. Depending on the research question, the unit of analysis was the hemisphere or the lobe within the actual recipient hemisphere. Because patients could contribute two hemispheres and multiple lobe observations, regression analyses used patient-clustered robust standard errors or models appropriate for correlated data. Complete records were used for the variables required by each model.

MMA-positive and strictly ECA-negative hemispheres were compared using multivariable logistic regression with robust standard errors clustered by patient. Covariates were age, sex, hemorrhagic presentation, bilateral involvement, disease duration, ACA and MCA occlusion, PCA arteriopathy, and grade of PCA-to-anterior leptomeningeal collateral supply. Disease duration was expressed in months and transformed as log(1 + months). Because groups were not individually matched, no paired analysis was performed.

Within MMA-positive hemispheres, multivariable logistic regression assessed associations between PCA involvement and posterior-division participation, supply to individual lobes, multilobar supply, MMA supply grade ≥2, and multiple independent dural entries. Main models adjusted for age, sex, Suzuki stage, ACA and MCA occlusion, and PCA leptomeningeal collateral grade, with standard errors clustered by patient. The Benjamini–Hochberg procedure controlled the false discovery rate across eight prespecified tests of associations between PCA involvement and MMA architectural features. Correlation analyses and restricted models were used to assess relationships among architectural measures.

The primary analysis of regional prior cortical infarction used conditional logistic regression stratified by the actual recipient hemisphere to compare MMA-covered with uncovered lobes within the same hemisphere. Prior cortical infarction in a lobe was the outcome, MMA coverage was the principal predictor, and lobe location was included as a covariate.

A sensitivity analysis was restricted to hemispheres containing both covered and uncovered lobes and variation in infarction status across lobes. As a complementary analysis, generalized estimating equations (GEE) with patient clustering assessed the association of MMA coverage with prior cortical infarction, adjusting for lobe location and relevant clinical and angiographic variables. Patient-level bootstrap resampling was performed 1,000 times, and the primary regional model was refitted after excluding each patient in turn to assess sensitivity to individual cases.

Exploratory perfusion analyses used Gaussian GEE models for log-transformed relative CBF or CBV, adjusted for lobe location and clustered by patient. Other supplementary hemisphere-level associations were evaluated with the corresponding regression models.

Effect estimates, 95% confidence intervals, and corresponding P values are reported for regression analyses. The study was reported in accordance with the Strengthening the Reporting of Observational Studies in Epidemiology (STROBE) statement.[13]

## Results

### Study Population and Spatial Patterns of MMA Supply

The detailed cohort included 459 patients and 591 hemispheres. Functional spontaneous MMA supply was identified in 290 hemispheres, functional supply from other ECA sources only in 8, and no functional ECA collateral supply in 293. Among MMA-positive hemispheres, 12 also received functional supply from other ECA branches, including the superficial temporal or occipital artery (Figure 1).

ACA occlusion (87.6% versus 53.9%) and PCA stenosis or occlusion (22.4% versus 3.8%) were more frequent in MMA-positive than in strictly ECA-negative hemispheres. In multivariable analysis, ACA occlusion (adjusted odds ratio [OR], 4.18 [95% CI, 2.33–7.50]) and PCA involvement (adjusted OR, 9.48 [95% CI, 4.83–18.62]) were associated with MMA-positive status. Higher PCA-to-anterior leptomeningeal collateral grade was also associated with MMA-positive status (adjusted OR per grade, 1.53 [95% CI, 1.24–1.88]), whereas MCA occlusion showed an inverse association (adjusted OR, 0.14 [95% CI, 0.05–0.43]; Table 1).

**Table 1.** Baseline Characteristics of Hemispheres Included in the Detailed Analysis.

| **Characteristic** | **Functional MMA positive<br>(n=290)** | **Other ECA only<br>(n=8)** | **Strict ECA negative<br>(n=293)** |
|---|---|---|---|
| Hemispheres | 290 | 8 | 293 |
| Patients represented | 245 | 7 | 209 |
| Age, y | 48.5 (38.0–54.0) | 46.0 (37.8–52.2) | 50.0 (42.0–56.0) |
| Male sex | 124 (42.8) | 3 (37.5) | 150 (51.2) |
| Ischemic presentation | 236 (81.4) | 5 (62.5) | 256 (87.4) |
| Hemorrhagic presentation | 51 (17.6) | 3 (37.5) | 33 (11.3) |
| Bilateral disease | 236 (81.4) | 7 (87.5) | 168 (57.3) |
| Disease duration, mo | 3.0 (1.0–12.0) | 3.0 (2.0–5.2) | 5.0 (2.0–13.0) |
| Suzuki stage | 4.0 (3.0–5.0) | 4.0 (3.8–5.0) | 4.0 (3.0–4.0) |
| ACA occlusion | 254 (87.6) | 6 (75.0) | 158 (53.9) |
| MCA occlusion | 267 (92.1) | 8 (100.0) | 284 (96.9) |
| PCA stenosis/occlusion | 65 (22.4) | 4 (50.0) | 11 (3.8) |
| PCA-to-anterior grade 2–3 | 130 (44.8) | 3 (37.5) | 77 (26.3) |
| Any prior infarction | 116 (40.0) | 3 (37.5) | 124 (42.3) |
| Deep infarction | 63 (21.7) | 1 (12.5) | 93 (31.7) |

Values are presented as median (interquartile range) or n (%). Except for the number of patients represented, data are summarized at the hemisphere level. Patients could contribute hemispheres to more than one group; therefore, patient counts across columns are not additive. The other-ECA-only group comprised 2 STA-only and 6 OA-only hemispheres and was excluded from the primary comparison between MMA-positive and strictly ECA-negative hemispheres. The ECA-negative comparison hemispheres were randomly selected without individual matching.Three MMA-positive and four strictly ECA-negative hemispheres were classified as asymptomatic and were therefore not included in the ischemic or hemorrhagic presentation categories.
ACA indicates anterior cerebral artery; ECA, external carotid artery; MCA, middle cerebral artery; MMA, middle meningeal artery; OA, occipital artery; PCA, posterior cerebral artery; and STA, superficial temporal artery.

Of the 290 MMA-positive hemispheres, 208 (71.7%) had anterior-division supply only, 64 (22.1%) had combined anterior- and posterior-division supply, and 18 (6.2%) had posterior-division supply only. The frontal lobe was the most common recipient region (253 hemispheres [87.2%]), followed by the parietal (101 [34.8%]), temporal (53 [18.3%]), and occipital (37 [12.8%]) lobes.

The extent of MMA cortical coverage and the number of dural entries varied across hemispheres. Multilobar supply was present in 115 (39.7%), MMA cortical supply grade ≥2 in 95 (32.8%), and multiple independent dural entries in 109 (37.6%). Of 64 hemispheres supplied by both MMA divisions, 61 had multilobar supply. Cross-midline MMA supply was observed in 23 hemispheres (7.9%).

### Intracranial Arteriopathy and MMA Supply Architecture

PCA stenosis or occlusion was present in 65 of the 290 MMA-positive hemispheres. Compared with the 225 hemispheres without PCA involvement, these hemispheres more often had posterior-division MMA participation (52.3% versus 21.3%), multilobar supply (63.1% versus 32.9%), and multiple independent dural entries (60.0% versus 31.1%).

After adjustment for age, sex, Suzuki stage, ACA and MCA occlusion, and PCA-to-anterior leptomeningeal collateral grade, PCA involvement remained associated with posterior-division participation (OR, 3.14 [95% CI, 1.56–6.35]), multilobar supply (OR, 2.96 [95% CI, 1.52–5.77]), and multiple independent entries (OR, 2.88 [95% CI, 1.47–5.64]). All three associations remained significant after correction for multiple testing (q=0.005). The estimate for MMA cortical supply grade ≥2 was in the same direction, but its confidence interval included the null (OR, 1.91 [95% CI, 0.94–3.88]; q=0.101). PCA involvement was also associated with temporal-lobe supply (OR, 3.50 [95% CI, 1.50–8.16]; q=0.007; Table 2 and Figure 4A).

**Table 2.** Associations Between PCA Arteriopathy and MMA Collateral Architecture.

| **Architecture outcome** | **No PCA arteriopathy (n=225)** | **PCA arteriopathy (n=65)** | **Adjusted OR (95% CI)** | **P value** | **FDR-adjusted q value** |
|---|---|---|---|---|---|
| Posterior-division participation | 48/225 (21.3) | 34/65 (52.3) | 3.14 (1.56–6.35) | 0.001 | 0.005 |
| Frontal supply | 198/225 (88.0) | 55/65 (84.6) | 0.80 (0.30–2.15) | 0.661 | 0.661 |
| Parietal supply | 70/225 (31.1) | 31/65 (47.7) | 2.03 (1.05–3.92) | 0.035 | 0.057 |
| Temporal supply | 27/225 (12.0) | 26/65 (40.0) | 3.50 (1.50–8.16) | 0.004 | 0.007 |
| Occipital supply | 23/225 (10.2) | 14/65 (21.5) | 1.78 (0.75–4.22) | 0.189 | 0.216 |
| Multilobar supply | 74/225 (32.9) | 41/65 (63.1) | 2.96 (1.52–5.77) | 0.001 | 0.005 |
| MMA supply grade ≥2 | 66/225 (29.3) | 29/65 (44.6) | 1.91 (0.94–3.88) | 0.076 | 0.101 |
| Multiple independent entries | 70/225 (31.1) | 39/65 (60.0) | 2.88 (1.47–5.64) | 0.002 | 0.005 |

Values are presented as n/N (%), unless otherwise indicated. Adjusted odds ratios (ORs) and 95% confidence intervals (CIs) were estimated from 8 separate multivariable logistic regression models, with PCA stenosis or occlusion as the exposure and each MMA architectural feature as the outcome. Models were adjusted for age, sex, Suzuki stage, ACA and MCA occlusion, and PCA-to-anterior leptomeningeal collateral grade, with standard errors clustered by patient. False discovery rate–adjusted q values were calculated using the Benjamini–Hochberg procedure across the 8 outcomes.
ACA indicates anterior cerebral artery; CI, confidence interval; MCA, middle cerebral artery; MMA, middle meningeal artery; OR, odds ratio; and PCA, posterior cerebral artery.

Multilobar MMA supply was also more common at later Suzuki stages. It was present in 51.5% of stage V–VI hemispheres versus 33.7% of stage I–IV hemispheres; the association persisted after adjustment for age, sex, and PCA involvement (OR, 2.13 [95% CI, 1.23–3.68]). Recorded disease duration showed no clear independent association with multilobar supply, MMA cortical supply grade ≥2, or multiple entries.

PCA arteriopathy and PCA-to-anterior leptomeningeal collateral filling had different patterns of association. Among MMA-positive hemispheres without PCA arteriopathy, 123 of 225 (54.7%) had grade 2–3 PCA leptomeningeal supply, compared with 7 of 65 (10.8%) with PCA involvement. PCA involvement was inversely associated with high-grade leptomeningeal supply in multivariable analysis (OR, 0.06 [95% CI, 0.02–0.17]). In contrast, PCA leptomeningeal collateral grade showed no clear independent association with posterior-division MMA participation, multilobar coverage, greater supply extent, or multiple entries.

Thus, MMA-positive hemispheres with PCA involvement less often had high-grade PCA leptomeningeal filling but more often had posterior-division participation, multilobar supply, and multiple independent entries. Representative angiograms illustrating different PCA collateral patterns are shown in Figure 2.

**Figure 2.**
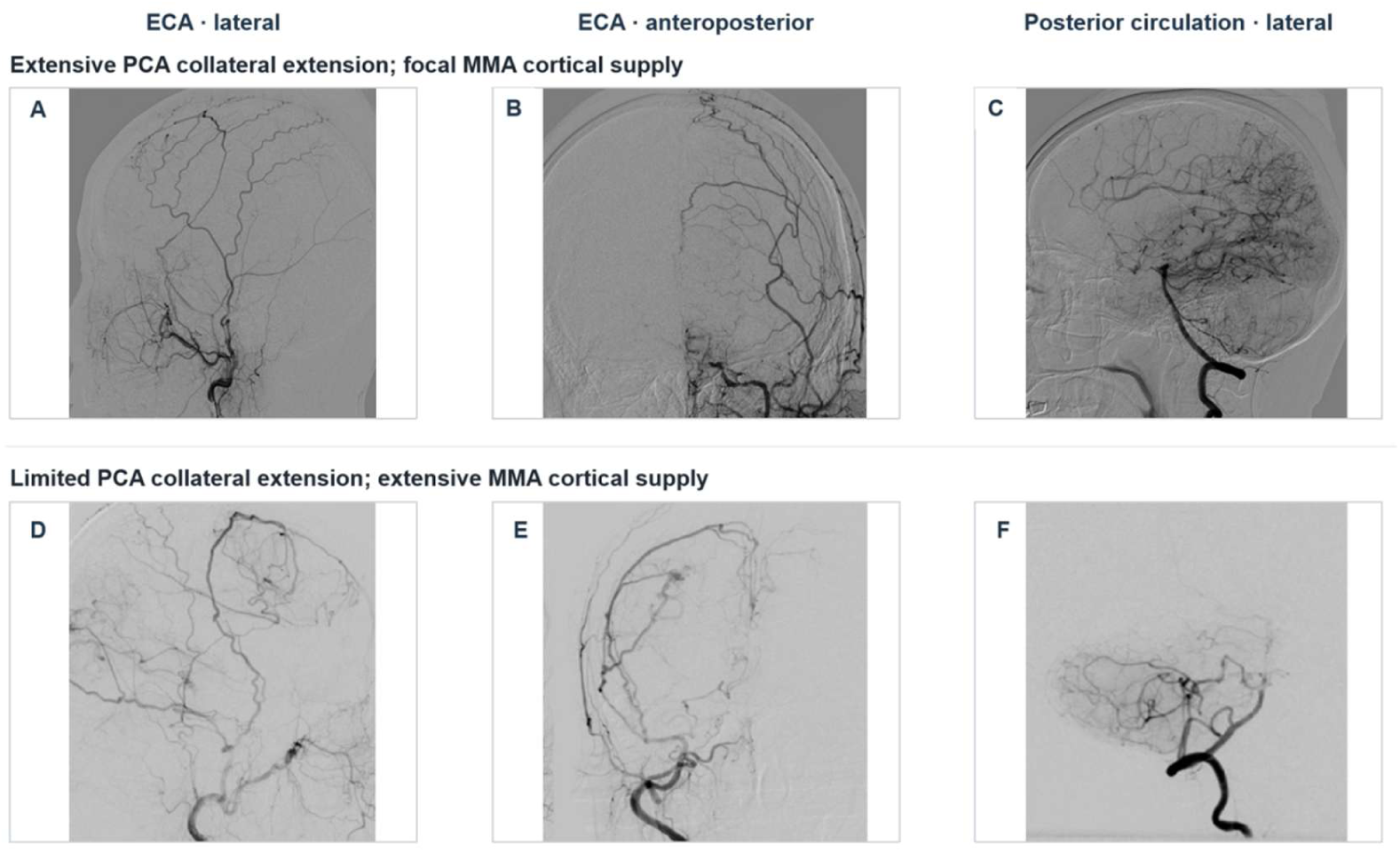
Contrasting PCA leptomeningeal and MMA cortical collateral patterns. Two representative cases illustrate different combinations of posterior cerebral artery (PCA) leptomeningeal collateral extension and transdural MMA cortical supply. Case 1 (A–C) shows extensive PCA collateral extension into the anterior circulation with relatively limited MMA cortical supply. Case 2 (D–F) shows limited PCA-to-anterior collateral extension with more extensive MMA cortical supply. Panels A, B, D, and E show external carotid angiography in lateral and anteroposterior projections; panels C and F show posterior circulation angiography in the lateral projection. PCA stenosis or occlusion was assessed separately from the extent of leptomeningeal collateral filling using the original DSA studies. These examples illustrate coexisting collateral patterns but do not establish a temporal or causal relationship between the two pathways.

Several architectural features overlapped anatomically. The number of recipient lobes was strongly correlated with the number of independent dural entries (Spearman ρ=0.85), and all 64 hemispheres with combined anterior- and posterior-division supply had multiple entries. When the analysis was restricted to the 208 hemispheres with anterior-division supply only, associations of PCA involvement with multilobar supply and multiple entries remained positive in direction, but both confidence intervals included the null. These observations suggest that the architectural measures describe related features rather than separate remodeling processes. Correlation and restricted-model results are provided in Supplemental Table S3.

### MMA Cortical Supply and Prior Ischemic Injury

Of the 290 MMA-positive hemispheres, 116 (40.0%) had a documented prior infarction and 174 (60.0%) did not. Among the latter, 64 were at Suzuki stage V–VI and 152 had ACA occlusion. Advanced intracranial arterial disease, functional MMA cortical supply, and the absence of a documented prior infarction therefore coexisted in some hemispheres.

At the hemisphere level, MMA-positive status was not independently associated with prior infarction (OR, 0.87 [95% CI, 0.58–1.31]; P=0.501). The lobar analysis, however, showed a different spatial pattern of prior cortical infarction in relation to MMA coverage.

After reconciling cross-midline supply by actual recipient side, 7 records were linked to and merged with the contralateral recipient hemisphere; 16 records without reliable recipient-side linkage were excluded from the regional model. The resulting dataset comprised 229 patients, 267 actual recipient hemispheres, and 1,068 cortical-lobe observations. Prior cortical infarction was documented in 89 of 418 MMA-covered lobes (21.3%) and 60 of 650 uncovered lobes (9.2%).

In the principal within-hemisphere comparison, conditional logistic regression included 84 informative hemispheres from 76 patients. After adjustment for lobe location, the odds ratio for prior cortical infarction in an MMA-covered versus uncovered lobe was 2.216 (95% CI, 1.130–4.344; P=0.021; Figure 4B).

In a restricted analysis of 82 hemispheres with variation in both MMA coverage and infarction status, the association remained positive (adjusted OR, 2.038 [95% CI, 1.032–4.026]; P=0.040). Patient-level bootstrap resampling yielded a 95% confidence interval of 1.240–4.004 for the principal model. A patient-clustered GEE model including all 1,068 lobe observations gave an OR of 1.697 (95% CI, 1.268–2.270). Regional model and bootstrap results are presented in Supplemental Table S2; leave-one-patient-out and related sensitivity analyses appear in Supplemental Table S3.

Three representative cases illustrate distinct relationships between current MMA supply and documented prior infarction: supply to a lobe with prior infarction, MMA-covered lobes without documented prior infarction, and prior infarction in a lobe outside the MMA-supplied territory (Figure 3). These cases show that current MMA coverage and prior cortical injury do not invariably overlap. The accompanying DWI and ADC images cannot, on their own, determine when the prior infarction occurred.

**Figure 3.**
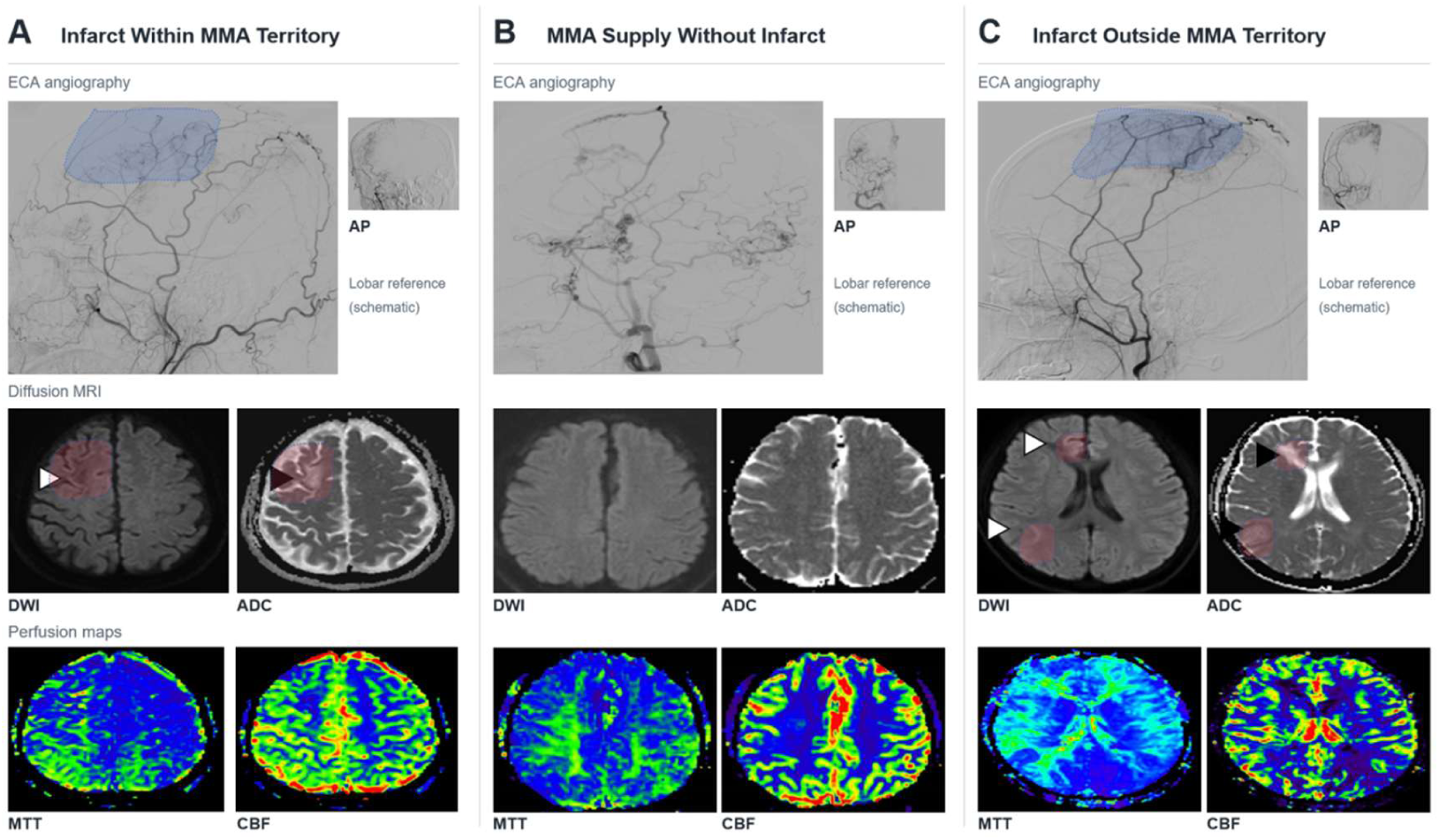
Regional correspondence between MMA cortical supply and documented prior infarction. Three representative cases illustrate different spatial relationships between current MMA cortical supply and documented prior infarction. Panel A shows MMA supply to a cortical lobe with documented prior infarction. Panel B shows MMA cortical supply in a hemisphere without documented prior infarction. Panel C shows prior infarction in lobes outside the current MMA-supplied territory. Each case includes external carotid angiography, diffusion-weighted imaging (DWI), apparent diffusion coefficient (ADC) maps, mean transit time (MTT), and cerebral blood flow (CBF) maps. The blue dotted outlines indicate approximate MMA-supplied cortical territories; colored overlays and arrowheads indicate the assigned locations of prior infarction. Lobar reference images are schematic. Prior infarction was determined from documented clinical history, medical records, and previous radiology reports, supplemented by available MRI. Original images from the infarction episode were unavailable for some patients. DWI and ADC were not used alone to determine infarct timing, and the spatial correspondence was assessed at the lobar level without voxel-level DSA–MRI registration.

In 82 MMA-positive hemispheres without prior infarction and with comparable perfusion ROIs, resting relative perfusion did not differ clearly between MMA-covered and uncovered lobes. The adjusted mean difference in log-relative CBF was −0.052 (95% CI, −0.194 to 0.090; P=0.476); the corresponding difference in log-relative CBV was 0.010 (95% CI, −0.082 to 0.103; P=0.825). Sample sizes and additional results are reported in Supplemental Table S4.

The hemisphere-level analysis showed no clear independent association between MMA-positive status and prior infarction. At the lobar level, however, currently MMA-covered regions more often had documented prior cortical infarction. This association was observed in within-hemisphere and sensitivity analyses, but the available data cannot determine whether infarction preceded or followed the establishment of functional MMA collaterals.

**Figure 4.**
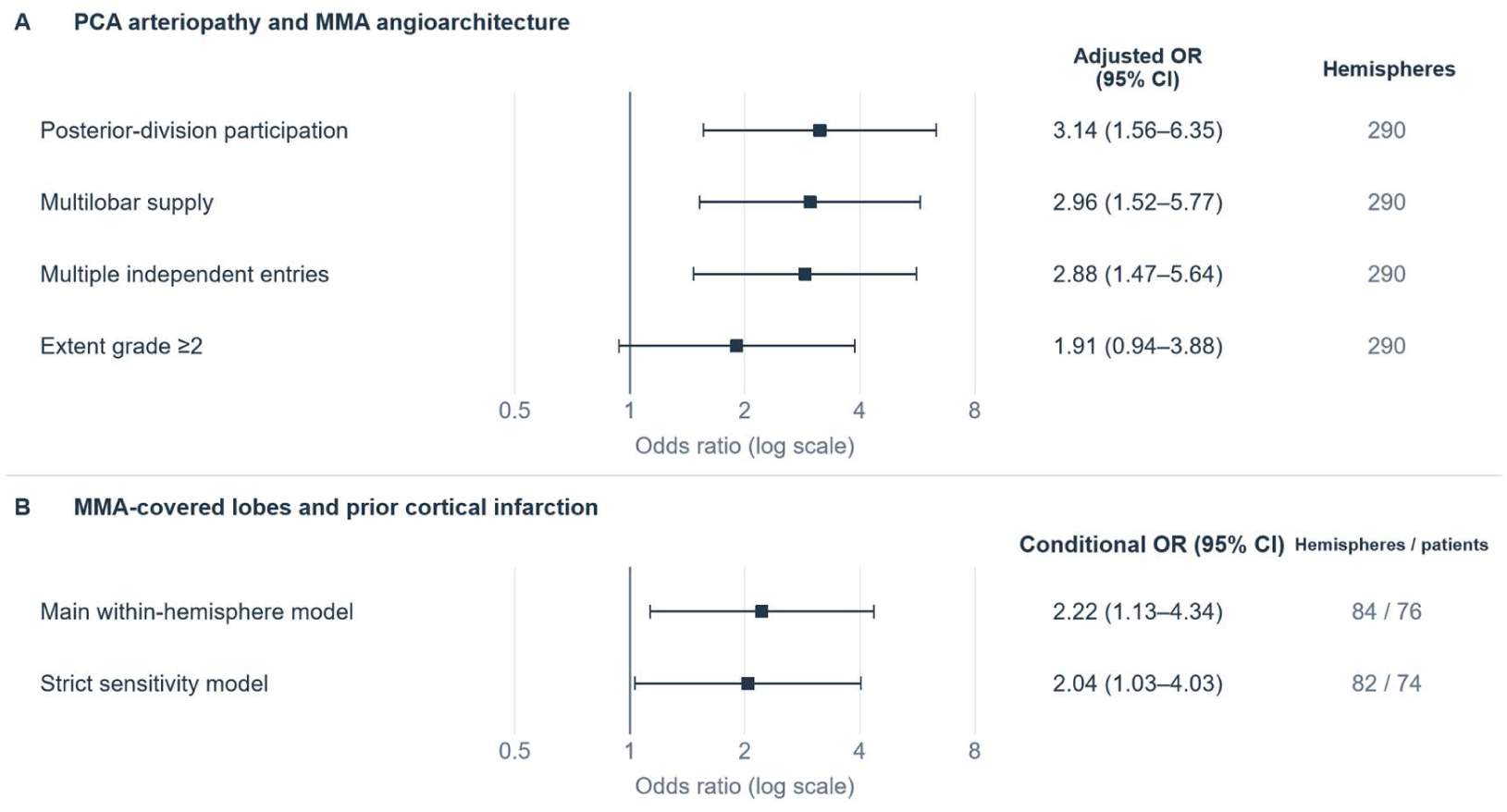
Associations of PCA arteriopathy with MMA collateral architecture and regional prior cortical infarction. (A) Forest plot showing adjusted associations of PCA stenosis or occlusion with four selected features of MMA collateral architecture: posterior-division participation, multilobar supply, multiple independent transdural entries, and MMA supply grade ≥2. Separate multivariable logistic regression models were adjusted for age, sex, Suzuki stage, anterior cerebral artery (ACA) and middle cerebral artery (MCA) occlusion, and PCA-to-anterior leptomeningeal collateral grade, with standard errors clustered by patient. Results for all eight architectural outcomes are presented in Table 2. (B) Within-hemisphere associations between MMA cortical coverage and documented prior cortical infarction, estimated using conditional logistic regression stratified by the actual recipient hemisphere and adjusted for lobe location. The primary model included 84 informative hemispheres from 76 patients; the restricted sensitivity model included 82 hemispheres from 74 patients. Squares represent odds ratios (ORs), horizontal lines indicate model-based 95% confidence intervals (CIs), and vertical reference lines indicate OR=1. The horizontal axes use a logarithmic scale. Patient-level bootstrap confidence intervals were estimated from 1,000 successful resamples and are reported separately Supplemental Table S2; they are not the intervals displayed by the horizontal lines.

## Discussion

In this study, we used preoperative digital subtraction angiography (DSA) to characterize the cortical territories and transdural routes of spontaneous functional MMA collaterals in moyamoya disease, examine their relationships with PCA involvement and PCA-to-anterior leptomeningeal supply, and investigate the spatial correspondence between MMA coverage and prior cortical infarction.

Spontaneous MMA collaterals in moyamoya disease most often arose from the anterior division and supplied frontal cortex, but their territorial extent and routes of entry differed across hemispheres. Hemispheres with PCA involvement more frequently had posterior-division MMA participation, temporal-lobe supply, multilobar coverage, and multiple independent dural entries. PCA arteriopathy and PCA-to-anterior leptomeningeal supply showed different patterns of association. At the hemisphere level, MMA-positive status was not independently associated with prior infarction; at the lobar level, areas receiving MMA supply were more likely to have a documented prior cortical infarction. Together, these findings indicate that the presence or absence of MMA collateralization alone does not capture how the existing supply network relates to intracranial arteriopathy and the spatial distribution of prior injury.

Earlier angiographic studies described MMA branch participation and recipient lobes in moyamoya disease, including the predominance of anterior-division and frontal supply.[9] Transdural collateralization has also been associated with later angiographic stage and selected surgical features,[10] and a study in adults suggested a hemodynamic contribution from ECA-derived transdural flow.[14] Our analysis focused on the cortical regions reached by established MMA collaterals and the dural routes by which they entered the intracranial compartment. Some hemispheres showed a limited anterior-division connection to frontal cortex, whereas others had supply from both divisions through multiple entries to several lobes. These anatomical measures were related rather than independent: recipient-lobe count correlated strongly with entry count, and combined division involvement coincided with multiple entries. Estimates became less precise in analyses restricted to anterior-division-only supply. The measures therefore describe existing vascular architecture, but should not be treated as independent indices of collateral capacity or combined into a clinically predictive score on the basis of these data.

The relationship between PCA disease and MMA architecture was a principal finding. PCA leptomeningeal anastomoses may supply ACA- and MCA-related cortex when anterior-circulation flow is restricted; involvement of the PCA itself can also alter the available posterior-circulation supply. Previous studies have linked PCA disease to ischemic burden, progression, and adverse clinical outcomes, and have documented posterior leptomeningeal routes to anterior-circulation territories.[6–8,15–18] By analyzing PCA stenosis or occlusion separately from PCA-to-anterior collateral filling, we found that the two measures were not associated with MMA architecture in the same way. Although MMA-positive hemispheres generally had higher PCA leptomeningeal grades than ECA-negative comparators, PCA collateral grade was not independently associated with the main MMA architectural features within the MMA-positive group. In contrast, hemispheres with PCA arteriopathy less often had extensive PCA-to-anterior filling and more often had MMA posterior-division involvement, multilobar coverage, and multiple dural entries.

This pattern does not establish that MMA collaterals developed in response to declining PCA supply. Both PCA leptomeningeal and MMA transdural routes may supply affected cortex, but they need not compete or substitute directly for each other. More elaborate MMA architecture in hemispheres with PCA disease could reflect the demands imposed by prolonged flow restriction, or both findings could reflect more widespread intracranial arteriopathy. Cross-sectional observations cannot distinguish these possibilities or show that MMA coverage expanded after PCA collateral supply declined. Longitudinal postoperative studies have reported recruitment and remodeling of native collateral routes as the supply environment changes after revascularization.[19–21] Those findings support the possibility of collateral plasticity, but postoperative changes cannot establish the sequence of collateral development in untreated disease. Our associations should therefore be interpreted within the broader collateral network.

A second finding was the spatial association between MMA coverage and prior cortical injury. No clear independent association was observed between MMA-positive status and prior infarction at the whole-hemisphere level. Within hemispheres, however, lobes currently supplied by the MMA more often had a documented prior cortical infarction than uncovered lobes. The association persisted in conditional models adjusted for lobe location, and sensitivity analyses and patient-level bootstrap resampling gave results in the same direction. Previous work has linked prominent transdural collaterals with greater relative perfusion impairment or particular patterns of ischemic injury.[11] Our analysis instead compared covered and uncovered lobes within the same recipient hemisphere. Assigning transmidline supply to its actual recipient side and consolidating multiple sources covering the same lobe reduced potential misclassification from arterial origin and duplicate coverage.

The regional association may be compatible with long-standing local perfusion compromise, but it does not show that MMA supply causes or prevents cortical injury. A lobe currently supplied by the MMA may have experienced severe flow restriction before transdural connections formed or enlarged. Alternatively, infarction may have occurred while those connections were already present but were insufficient at that time. The order of these events is unknown. Adaptive recruitment in response to chronic flow limitation is one plausible explanation, not a demonstrated mechanism; the data cannot establish that infarction itself induced MMA growth into the affected territory. The main conditional estimate came from 84 informative hemispheres. Although sensitivity analyses were directionally consistent, independent validation in larger populations is warranted. The lobar approach revealed a regional association that was not apparent from the simple hemisphere-level classification of MMA positivity.

Visible native MMA collaterals should not be equated with adequate hemodynamic compensation. In our cohort, 60% of MMA-positive hemispheres had no documented prior infarction, including some with ACA occlusion or late Suzuki stage; other hemispheres with substantial MMA supply had a history of cortical infarction. Thus, major arterial disease, angiographic collateral anatomy, and accumulated tissue injury did not correspond in a one-to-one manner. An infarction may have predated the currently visible collaterals, whereas the absence of a documented infarction does not prove that the collaterals are protective. Exploratory perfusion analyses found no clear difference in resting relative CBF or CBV between covered and uncovered lobes. These examinations, however, were obtained after collateral formation and cannot reconstruct earlier regional perfusion. Because moyamoya disease is often bilateral, contralateral homologous regions are imperfect reference tissues; relative bilateral ratios do not quantify absolute tissue blood flow. Similar resting values also do not imply preserved cerebrovascular reserve. Arterial spin labeling, including vessel-selective techniques, may help define the contributions of individual arterial sources,[22–24] while cerebrovascular reactivity testing provides information not captured by resting perfusion alone.[25] Angiographic MMA coverage should therefore be read as evidence of an existing anatomical supply route, whose functional adequacy requires separate hemodynamic assessment.

These findings have a practical implication for the preoperative assessment of existing MMA supply routes. When an MMA branch demonstrably fills cortical arteries, its transdural entry is part of the established collateral network rather than simply a dural vessel. Some of these routes may traverse a planned craniotomy or dural opening. Identifying their source, course, and dural entry before surgery may help the surgeon recognize vessels at risk of inadvertent injury. Surgical anatomical studies and technical reports have emphasized recognition and preservation of MMA and related transdural collaterals,[26,27] and postoperative observational studies suggest that some MMA pathways may continue to remodel after revascularization.[19–21] Together, these observations support avoiding unnecessary damage to established functional MMA supply routes when technically feasible. Our study did not compare clinical outcomes after preservation versus injury of MMA collaterals and cannot show that protecting a particular MMA pattern reduces perioperative stroke risk. Nor should prominent native collaterals alone justify delaying or withholding revascularization. Persistent ischemic symptoms, perfusion impairment, and reduced cerebrovascular reserve require treatment decisions based on clinical presentation and objective hemodynamic assessment.[3–5]

Several limitations should be considered. First, this was a single-center retrospective study. Although strictly ECA-negative comparison hemispheres were selected at random, they were not individually matched, and analyses relied on a selected detailed cohort; selection bias and unmeasured confounding remain possible. Second, one preoperative DSA examination documented the collateral anatomy at a single time point. We could not establish the temporal order of intracranial arterial disease, collateral development, and infarction, or distinguish increased flow through pre-existing transdural connections from new vessel formation. Third, several architectural measures were strongly correlated anatomically; their regression associations should not be interpreted as separate compensatory mechanisms. Fourth, injury correspondence could be assessed only at the lobar level. Prior infarctions were supported by clinical records and imaging reports, but original images from some outside hospitals were unavailable and structural MRI sequences at our center were incomplete. Precise registration of MMA supply boundaries with historical infarct extent was therefore not possible. Recipient-side records were also incomplete for some cross-midline supply, and relatively few hemispheres contributed information to the conditional analysis. Finally, the exploratory perfusion data came from differing clinical acquisition conditions and were analyzed as within-examination bilateral ratios. Standardized quantitative perfusion, cerebrovascular reserve assessment, and direct comparisons of revascularization outcomes across MMA patterns were unavailable. Longitudinal angiography, more precise recipient-territory mapping, and standardized hemodynamic assessment in independent cohorts will be needed to evaluate the functional and clinical significance of these patterns.

## Conclusions

Spontaneous functional MMA collaterals constitute a variable component of native cortical supply in moyamoya disease, with their architecture associated with PCA involvement. MMA cortical coverage is spatially associated with prior infarction, linking the distribution of transdural collateral supply to the regional pattern of established cortical injury. Delineating MMA recipient territories and dural entries before revascularization may help identify functional routes that should be preserved when feasible.

## Data Availability

Data are available from the corresponding author upon reasonable request and is subject to ethics board approval.

## Acknowledgments

We thank the individuals who contributed to the study or manuscript preparation but did not meet the criteria for authorship.

## Data Access and Responsibility

Liming Zhao had full access to the source data and takes responsibility for the integrity of the data, the analysis, and the accuracy of the statistical results.

## Nonstandard Abbreviations and Acronyms

ACA: anterior cerebral artery
ADC: apparent diffusion coefficient
CBF: cerebral blood flow
CBV: cerebral blood volume
CI: confidence interval
DSA: digital subtraction angiography
DWI: diffusion-weighted imaging
ECA: external carotid artery
GEE: generalized estimating equations
MCA: middle cerebral artery
MMA: middle meningeal artery
MRI: magnetic resonance imaging
OR: odds ratio
PCA: posterior cerebral artery
ROI: region of interest.

